# Genotype-phenotype analysis of *TARDBP* variants

**DOI:** 10.64898/2026.12.16.26369319

**Authors:** Leon Crowley, Dulcie Keeley, Simon Topp, NYGC ALS Consortium, Project MinE ALS Sequencing Consortium, Alfredo Iacoangeli, Jemeen Sreedharan

**Author notes:** Correspondence to: Jemeen Sreedharan, Department of Basic and Clinical Neuroscience, Maurice Wohl Clinical Neuroscience Institute, Institute of Psychiatry, Psychology and Neuroscience (IoPPN), King’s College London, London SE5 9RT, UK.

## Abstract

The multifunctional DNA/RNA binding protein TDP-43 is central to the pathogenesis of amyotrophic lateral sclerosis (ALS). Variants in *TARDBP,* the gene encoding TDP-43, have largely been associated with ALS, but have also been reported in frontotemporal dementia (FTD) and a range of other neurological conditions. In an attempt to elucidate potential mechanisms underlying disease pathogenesis, we performed a genotype-phenotype analysis of mutant *TARDBP* cases collated from published literature and publicly available genome sequencing consortia. A total of 86 distinct coding variants were identified across 809 cases, of which 640 ALS cases were attributable to 74 variants. Overall, *TARDBP*-ALS was significantly associated with a younger age of onset and longer disease duration when compared with apparently sporadic ALS datasets. These cohort-level observations were heavily influenced by M337V, which accounts for 13.8% of cases and has the longest median estimated survival of any variant (164 months). Among the 26 most frequent variants, G298S and G376D carriers were the most rapidly progressive while A321D, S375G and W385G presented at the youngest age. Certain variants were found exclusively in patients with dementia (P112H, I239V, K263E, S292del) or myopathy (G376V, W385IfsTer10). These results highlight that specific *TARDBP* variants can be associated with distinct phenotypes, likely due to very different effects on TDP-43 function. These results will help guide the use of novel gene silencing approaches targeting specific alleles in rare cases of *TARDBP*-ALS. More broadly, mechanistic studies comparing these distinct variants in parallel will help yield insights into how TDP-43 functions and may inform therapeutic approaches for sporadic ALS.

## Introduction

Amyotrophic lateral sclerosis (ALS) is a neurodegenerative disease that causes paralysis, ultimately leading to respiratory failure and death. One of the challenges in understanding and treating ALS arises from its marked clinical phenotypic heterogeneity. Some patients present with weakness in the limbs, others with dysphagia and dysarthria. Progression is also variable, with survival ranging from months to decades.^1^ Some develop behavioural changes or frank frontotemporal dementia (FTD),^2–4^ while others retain normal cognitive function throughout the disease course. Understanding the causes of this clinical heterogeneity should improve stratification for clinical trials, and lead to more personalised management of patients, including more accurate prognostication.

Nearly all cases of ALS and half of FTD cases are characterised by the cytoplasmic mislocalisation and aggregation of TAR DNA-binding protein of 43 kDa (TDP-43).^5,6^ TDP-43 is a multidomain DNA/RNA binding protein with complex roles in RNA metabolism. Importantly, mutations in *TARDBP*, the gene encoding TDP-43, occur in approximately 1% of patients with ALS.^7,8^ Over 80 *TARDBP* variants, shown in **Fig. 1**, have been identified in ALS, FTD and other neurodegenerative conditions. Most are extremely rare and have not been studied in detail, yet each variant offers a unique opportunity to understand the mechanisms underlying TDP-43 dysfunction.

**Figure 1.**
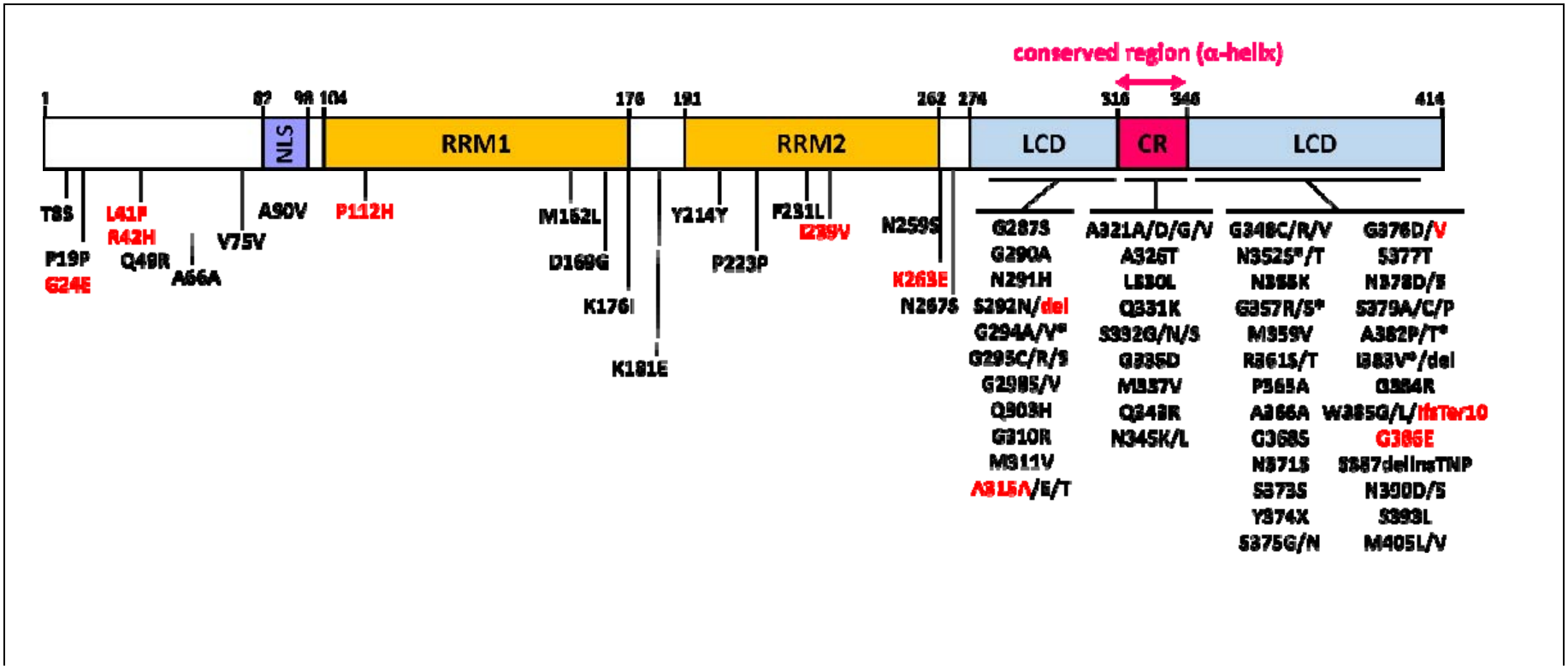
Variants identified in the coding region of *TARDBP.* Variants shown in red have exclusively been reported in individuals with non-ALS phenotypes. Asterisks indicate variants reported as homozygous. NLS; nuclear localisation sequence; RRM, RNA-recognition motif; LCD, low-complexity domain; CR, conserved region; fs, frameshift; del, deletion; delins, deletion/insertion.

While many TDP-43 variants are proximal to one another in the C-terminal low complexity domain (LCD), *in vitro* studies have suggested that they can have very different effects on TDP-43 behaviour. The amino acid composition of the LCD can influence the propensity of TDP-43 to phase separate and interact with other proteins and RNA targets.^9,10^ Furthermore, unique TDP-43 variants have increasingly been reported in patients who don’t have ALS but have other neurodegenerative conditions and even muscle disease.^11,12^ Thus, we reasoned that a detailed genotype-phenotype analysis would help to gain insight into the potential mechanisms through which diverse alleles potentiate clinical pathology.

In the ALS field, genotype-phenotype analyses have been conducted in pathogenic variants of *SOD1*, the first gene linked with disease.^13^ *SOD1-*mediated ALS is characterised by a younger median age of onset relative to sporadic disease, with survival varying considerably by genotype.^14^ For example, the A5V variant is associated with shorter survival, whereas H47R is associated with a more protracted disease course. Disease duration also differs by sex, with men surviving for a shorter duration than women.^15^

Regarding TDP-43, a previous genotype-phenotype study of 145 *TARDBP*-ALS patients found that overall, disease onset was earlier, duration was longer and upper-limb onset was more prevalent when compared to 737 individuals with apparently sporadic ALS.^16^ More detailed genotype-phenotype analysis was limited as only five *TARDBP* variants were seen in more than five patients each. Another review of 267 individuals with *TARDBP*-ALS analysed the clinical phenotypes of the four most common variants: M337V, A382T, G294V and G298S.^17^ Significant differences across variants were reported for disease duration: M337V carriers showed a longer disease duration than all other variants, whilst G294V and G298S carriers had shorter disease durations. No significant differences in age of onset were reported across variants.

While informative, these studies were limited in their ability to interrogate certain *TARDBP* variants due to small sample sizes. In recent years, however, many more mutant *TARDBP* cases have been reported. Here, we present a comprehensive genotype-phenotype analysis of 640 *TARDBP*-ALS cases collated from published literature and large-scale ALS genome sequencing consortia, representing the largest cohort to date.

## Materials and methods

### PubMed literature clinical data collection

Demographic and clinical characteristics of *TARDBP*-variant carriers were manually collated from 129 papers published on PubMed. Apparent duplicates were excluded. Age of onset was recorded as the point of first symptom appearance. Disease duration in months, sex at birth, survival status at the time of publication and cognitive impairment were recorded along with clinical diagnosis. For ALS and ALS-FTD cases, site of onset was categorised as bulbar, spinal or mixed. Where possible, upper or lower limb manifestation was also noted for individuals with spinal onset. Individuals with no family history were recorded as apparently sporadic. Some clinical cases were included despite the absence of DNA sequencing. This was only in instances of clear autosomal dominant inheritance across multiple generations in which at least one family member had been genotyped. In some instances of missing data, corresponding authors were contacted for further clinical information as indicated. We thank these authors for their cooperation.

### Project MinE, Answer ALS and NYGC ALS Consortium clinical data collection

Clinical details of additional *TARDBP*-ALS patients were acquired from the Project MinE,^18^ NYGC ALS Consortium and Answer ALS^19^ cohorts. All variants across the *TARDBP* locus, identified from whole genome sequencing, were extracted from each cohort, annotated in wANNOVAR^20^ and filtered to remove those with a frequency in gnomAD v4.1 >1%. Synonymous and untranslated region (UTR) variants were excluded. Intronic variants were also excluded unless located at an essential splice site, defined as the first or last two positions of an intron and therefore predicted to affect splicing. Demographic data for the carriers of the remaining variants was then extracted, where available. Number of ALS cases in each cohort at the time of access were as follows: Project MinE: *n* = 6,646; NYGC ALS Consortium: *n* = 3,914; Answer ALS: *n* = 852.

### Comparator cohorts

To compare age of onset and survival in *TARDBP-*ALS to other forms of ALS, we leveraged the *SOD1* and sporadic comparator cohorts available on the SOD1-ALS browser.^21^ This open access web tool contains a clinical dataset of 1,383 people with *SOD1*-ALS and 13,469 individuals with apparently sporadic ALS. The sporadic cohort was generated from population-based datasets of ALS in five European populations (UK, Netherlands, Italy, Ireland and Belgium) and the United States as described previously.^14^

### Statistical analysis

The SOD1-ALS browser was used for comparative phenotype analysis. *TARDBP*, *SOD1* and sporadic datasets were filtered for a clinical diagnosis of ALS. Time-to-event analyses were performed using Cox proportional hazards (CPH) regression to identify *TARDBP* variants significantly associated with age of onset and disease duration. Analyses were restricted to variants observed in five or more individuals. Age of onset models were adjusted for sex and site of onset, and disease-duration models were additionally adjusted for age of onset. Under these criteria, 26 variants were eligible for age-of-onset analyses and 20 variants for disease-duration analyses. Bonferroni correction was subsequently applied with a significance threshold of *P* < 0.00192 for age of onset and *P* < 0.0025 for disease duration. Survival analysis was performed in the browser using a previously described R survival package (version 3.5.5).^21^

## Results

### Dataset Description

From our literature review, we identified 724 patients with variants in *TARDBP* across a variety of diseases. Clinical phenotype data was obtained from a further 85 *TARDBP*-ALS patients via the Project MinE, NYGC ALS Consortium and Answer ALS databases, to give a total of 809 clinical cases with variants in *TARDBP* (**Table 1, Supplementary Table 1**). Of these, 640 were diagnosed with ALS (including ALS-FTD), with 74 unique, non-synonymous coding variants identified. A further 69 cases were diagnosed with FTD with no reported motor phenotype; the L41F, R42H, P112H, I239V, K263E and S292del variants were uniquely observed in cases of dementia. The remaining 100 patients presented with a range of other phenotypes including myopathy, facial onset sensory and motor neuronopathy, parkinsonism and corticobasal syndrome (**Supplementary Table 1**). A pictorial summary of the variants and their clinical association is given in **Fig. 1**. For details of which records were excluded, see the modified CONSORT diagram (**Supplementary Fig. 2**).

**Table 1.**
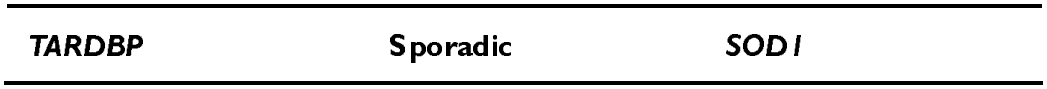
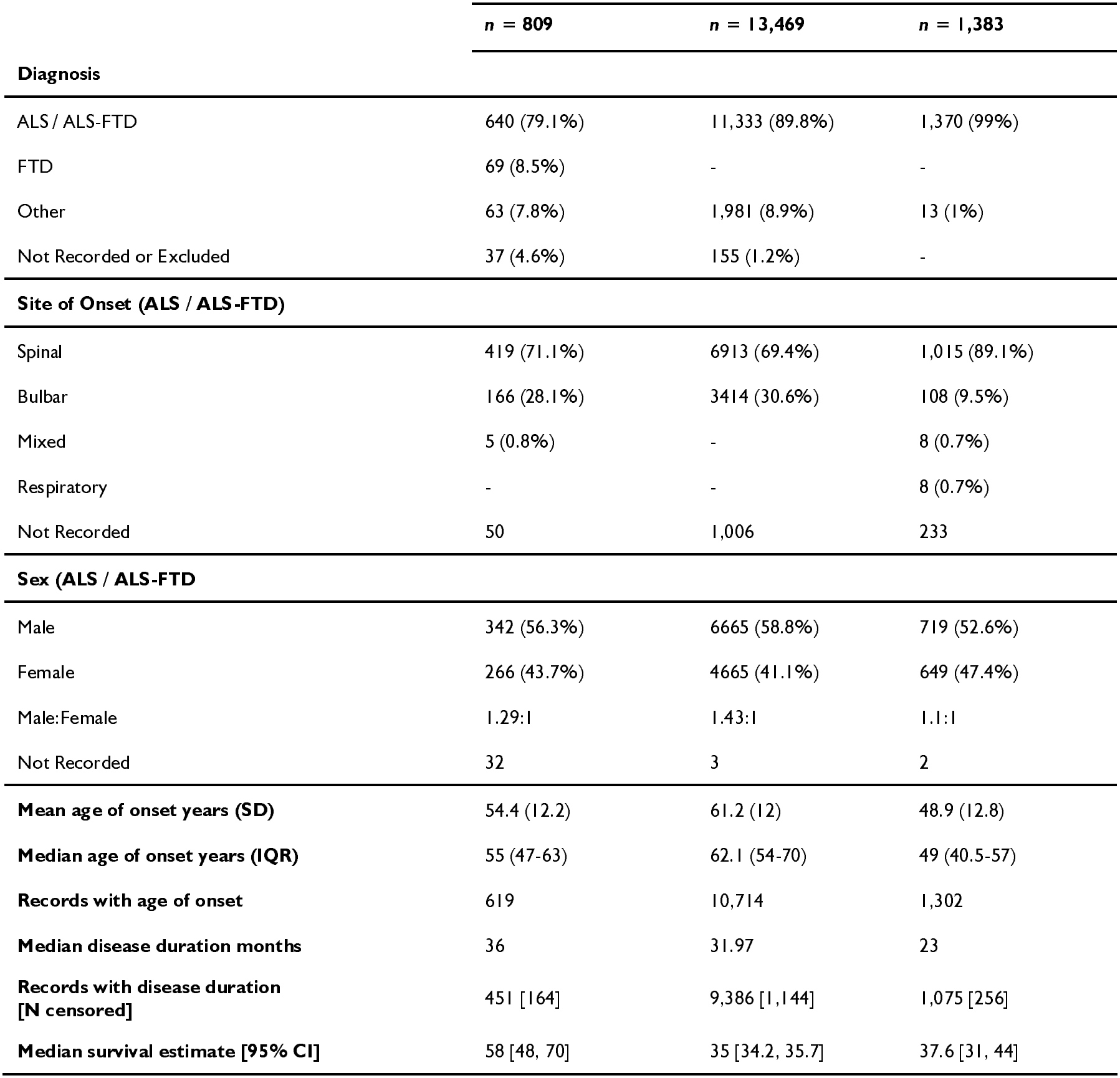
Demographic and clinical details of *TARDBP*, *SOD1* and sporadic cohorts.

|  | ***TARDBP*** | **Sporadic** | ***SOD1*** |
|  | ***n* = 809** | ***n* = 13,469** | ***n* = 1,383** |
|---|---|---|---|
| **Diagnosis** |  |  |  |
| ALS / ALS-FTD | 640 (79.1%) | 11,333 (89.8%) | 1,370 (99%) |
| FTD | 69 (8.5%) | - | - |
| Other | 63 (7.8%) | 1,981 (8.9%) | 13 (1%) |
| Not Recorded or Excluded | 37 (4.6%) | 155 (1.2%) | - |
| **Site of Onset (ALS / ALS-FTD)** |  |  |  |
| Spinal | 419 (71.1%) | 6913 (69.4%) | 1,015 (89.1%) |
| Bulbar | 166 (28.1%) | 3414 (30.6%) | 108 (9.5%) |
| Mixed | 5 (0.8%) | - | 8 (0.7%) |
| Respiratory | - | - | 8 (0.7%) |
| Not Recorded | 50 | 1,006 | 233 |
| **Sex (ALS / ALS-FTD** |  |  |  |
| Male | 342 (56.3%) | 6665 (58.8%) | 719 (52.6%) |
| Female | 266 (43.7%) | 4665 (41.1%) | 649 (47.4%) |
| Male:Female | 1.29:1 | 1.43:1 | 1.1:1 |
| Not Recorded | 32 | 3 | 2 |
| **Mean age of onset years (SD)** | 54.4 (12.2) | 61.2 (12) | 48.9 (12.8) |
| **Median age of onset years (IQR)** | 55 (47-63) | 62.1 (54-70) | 49 (40.5-57) |
| **Records with age of onset** | 619 | 10,714 | 1,302 |
| **Median disease duration months** | 36 | 31.97 | 23 |
| **Records with disease duration<br>[N censored]** | 451 [164] | 9,386 [1,144] | 1,075 [256] |
| **Median survival estimate [95% CI]** | 58 [48, 70] | 35 [34.2, 35.7] | 37.6 [31, 44] |

### Age of onset and survival analysis in TARDBP-ALS

In our *TARDBP*-ALS dataset, 619 cases had a recorded age of onset and 450 had survival data; the equivalent numbers in the sporadic-ALS dataset were 10,714 and 9,386, respectively. Age of onset for *TARDBP*-ALS ranged from 17-85 years and disease duration ranged from 5-324 months (**Supplementary Table 1**). We observed a significantly younger median age of ALS onset in individuals with variants in *TARDBP* compared to those with sporadic ALS (55 vs 62 years; adjusted CPH: HR = 1.53, 95% CI 1.29–1.81, *P* = 1.22×10⁻⁶; **Supplementary Fig. 3**). This younger age of onset was significant in both males (adjusted CPH: HR = 1.54, 95% CI 1.24–1.92, *P* = 9.33×10⁻^5^) and females (adjusted CPH: HR = 1.54 95% CI 1.19–2.01, *P* = 0.00123) with *TARDBP*-ALS (**Supplementary Table 2**).

*TARDBP*-ALS was associated with significantly longer survival compared to sporadic ALS (unadjusted HR = 0.585, 95% CI 0.523–0.653; log-rank *P* = 1.431×10^-19^; **Supplementary Fig. 4**), with a median estimated disease duration of 58 months (95% CI 50–70) compared to 35 months (95% CI 34–36) in sporadic ALS. As younger age of onset is itself associated with longer survival in ALS,^22^ the increased survival may partly reflect the earlier disease onset observed in *TARDBP*-ALS. After adjustment for sex, site of onset, and age of onset, this survival advantage remained significant (adjusted CPH: HR = 0.661, 95% CI 0.525–0.833, *P* = 4.38×10⁻⁴), indicating that the effect is not solely attributable to the younger age of onset. This survival advantage was observed in both males (adjusted CPH: HR = 0.570, 95% CI 0.403–0.805, *P* = 0.001) and females (adjusted CPH: HR = 0.706, 95% CI 0.510–0.977, *P* = 0.036).

The two most frequent variants were A382T (*n* = 113) and M337V (*n* = 88), accounting for 17.7% and 13.8% of all *TARDBP*-ALS cases, respectively. We investigated the extent to which these two variants may be driving the overall group effect of *TARDBP*-ALS on age of onset and survival. Removal of A382T cases alone did not significantly alter the survival advantage (adjusted CPH: HR = 0.673, 95% CI 0.523–0.865, *P* = 0.00196), whereas removal of M337V alone was sufficient to abolish it entirely (estimated disease duration = 48 months, 95% CI 42–54; adjusted CPH: HR = 1.17, 95% CI 0.880–1.55, *P* = 0.281), indicating that the prolonged disease duration observed in *TARDBP*-ALS is predominantly driven by the M337V variant. Consistent with this, when both A382T and M337V were removed, the remaining *TARDBP*-ALS cases had significantly worse survival compared to sporadic ALS (adjusted CPH: HR = 1.48, 95% CI 1.09–2.01, *P* = 0.011). Removal of either M337V or A382T or both together did not significantly affect age of onset (**Supplementary Table 2**).

### Sex & Site of Onset in TARDBP-ALS

Men have a higher risk of ALS than women. Indeed, in *TARDBP*-ALS, we observed a male-to-female ratio of 1.29:1. This is similar to that observed in the sporadic ALS comparator cohort (1.43:1), and the proportion of male and female cases did not differ significantly between *TARDBP*-ALS and sporadic ALS (χ^2^ = 1.466, two-tailed *P* = 0.2260). We observed no significant differences between male and female *TARDBP*-ALS patients in age of onset (median 54 vs 57 years respectively; Mann-Whitney U, *P* = 0.198), disease duration (median 37 vs 47.5 months; Mann-Whitney U, *P* = 0.411), or survival (log-rank *P* = 0.984; **Supplementary Fig. 5**), with a median estimate of 60 months for both sexes. A modest difference in age of onset between sexes (1.99 years later in females) was observed after adjustment for site of onset, though this did not reach statistical significance (β = 1.99 years, 95% CI 0.02–4.00, *P* = 0.052).

A predominance of upper-limb onset has previously been reported in *TARDBP*-ALS.^16^ In our cohort, 71.1% (*n* = 419) of individuals were diagnosed with spinal-onset disease. Of the 237 spinal-onset cases with reported limb region of onset, 147 (62.0%) had upper-limb onset compared to 90 (38.0%) with lower-limb onset. The remaining 182 spinal-onset cases did not specify the site of initial involvement. Intriguingly, carriers of the M337V variant (*n* = 88) showed a striking divergence from the cohort-wide pattern, with 55.7% presenting with bulbar-onset ALS.

Bulbar-onset *TARDBP*-ALS was associated with a significantly older age of onset compared with spinal-onset *TARDBP*-ALS (β = 3.38 years, 95% CI 1.17–5.59, *P* = 0.003; Mann-Whitney U, *P* = 0.026). Bulbar-onset ALS generally displays faster progression,^22^ yet we found no significant difference in survival between *TARDBP*-ALS patients with bulbar- and spinal-onset disease (median 60 vs 58 months; log-rank *P* = 0.74). We surmised this discrepancy could be due to the relative over-representation of bulbar-onset ALS in M337V carriers, together with the prolonged disease duration observed with this variant. Indeed, after excluding M337V cases, we found that bulbar-onset *TARDBP*-ALS was associated with shorter survival compared with spinal-onset (median 28 vs 52 months; log-rank *P* = 2.36×10⁻⁵). This demonstrates that the M337V variant masks a survival disadvantage associated with bulbar onset in *TARDBP*-ALS.

### Variant level age of onset and survival analyses

To identify which variants were strongly associated with age of onset and disease duration, we performed time-to-event analyses using Cox proportional hazards regression on variants with a sample size of five or more (*n*_variants_ = 26). Although there was considerable variation in age of onset and disease duration across these *TARDBP* variants (**Fig. 2**), eight were significantly associated with a younger age of onset compared to sporadic ALS following Bonferroni correction: G295S, G298S, A321D, M337V, G348C, G348V, S375G and W385G (**Fig. 3**). The youngest median age of onset was observed among individuals with the A321D (36 years, *n* = 6) and W385G variants (38 years, *n* = 5). No *TARDBP* variant was significantly associated with an older age of onset than sporadic ALS.

**Figure 2.**
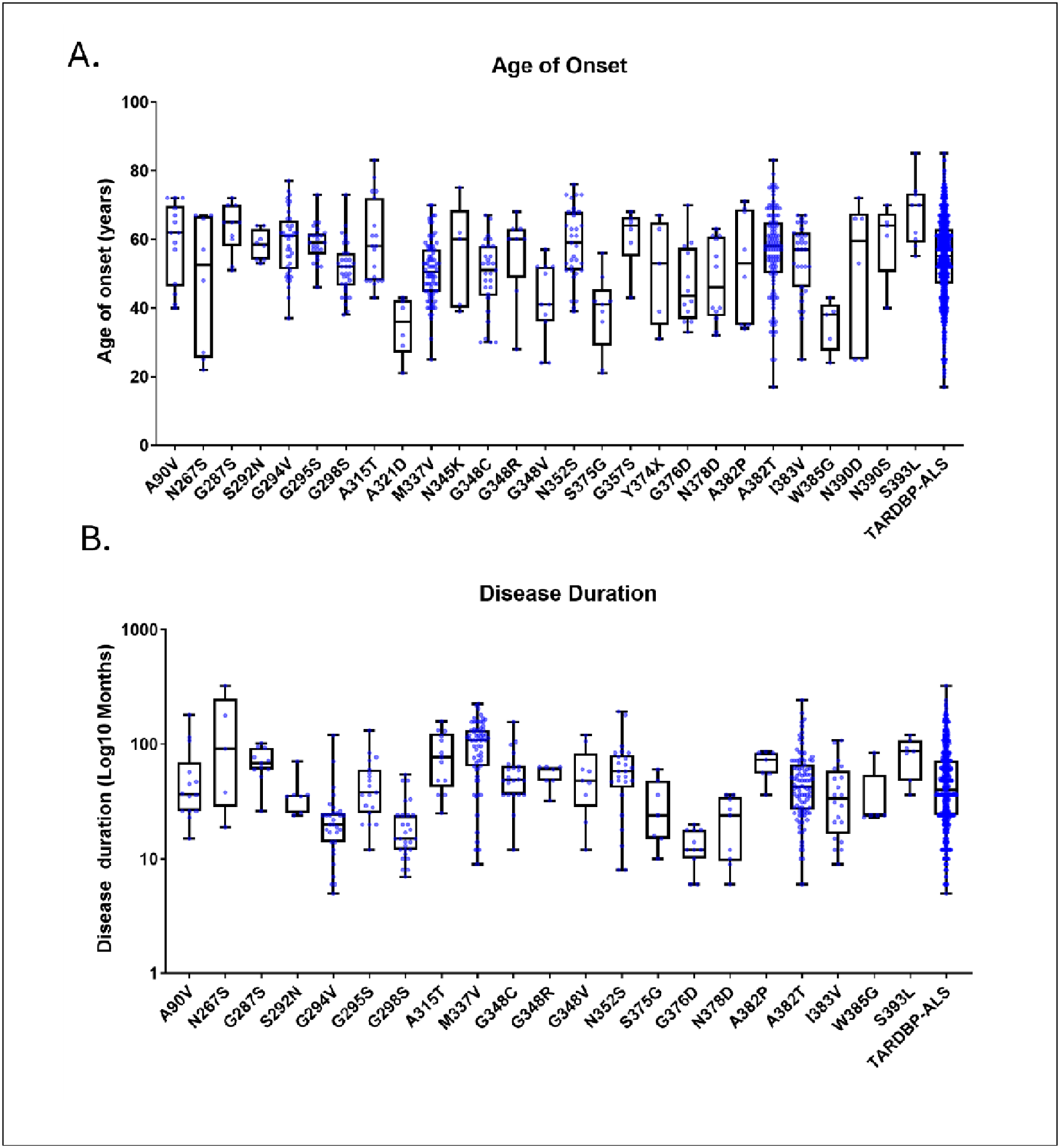
Variation in age of onset and disease duration across *TARDBP* variants. Variants with five or more ALS cases are shown, with all *TARDBP*-ALS cases pooled shown in the rightmost column. (**A**) Age of onset (years) by *TARDBP* variant. Median age of onset is indicated by the central line, with boxes representing the interquartile range (IQR) and whiskers indicating minimum and maximum values. Individual data points are shown in blue. Age of onset ranged from 17–85 years across the cohort. (**B**) Disease duration (months) by *TARDBP* variant, displayed on a log₁₀ scale. Median disease duration is indicated by the central line, with boxes representing the IQR and whiskers indicating minimum and maximum values. Individual data points are shown in blue. Box plots include censored observations and are unadjusted for sex and site of onset.

**Figure 3.**
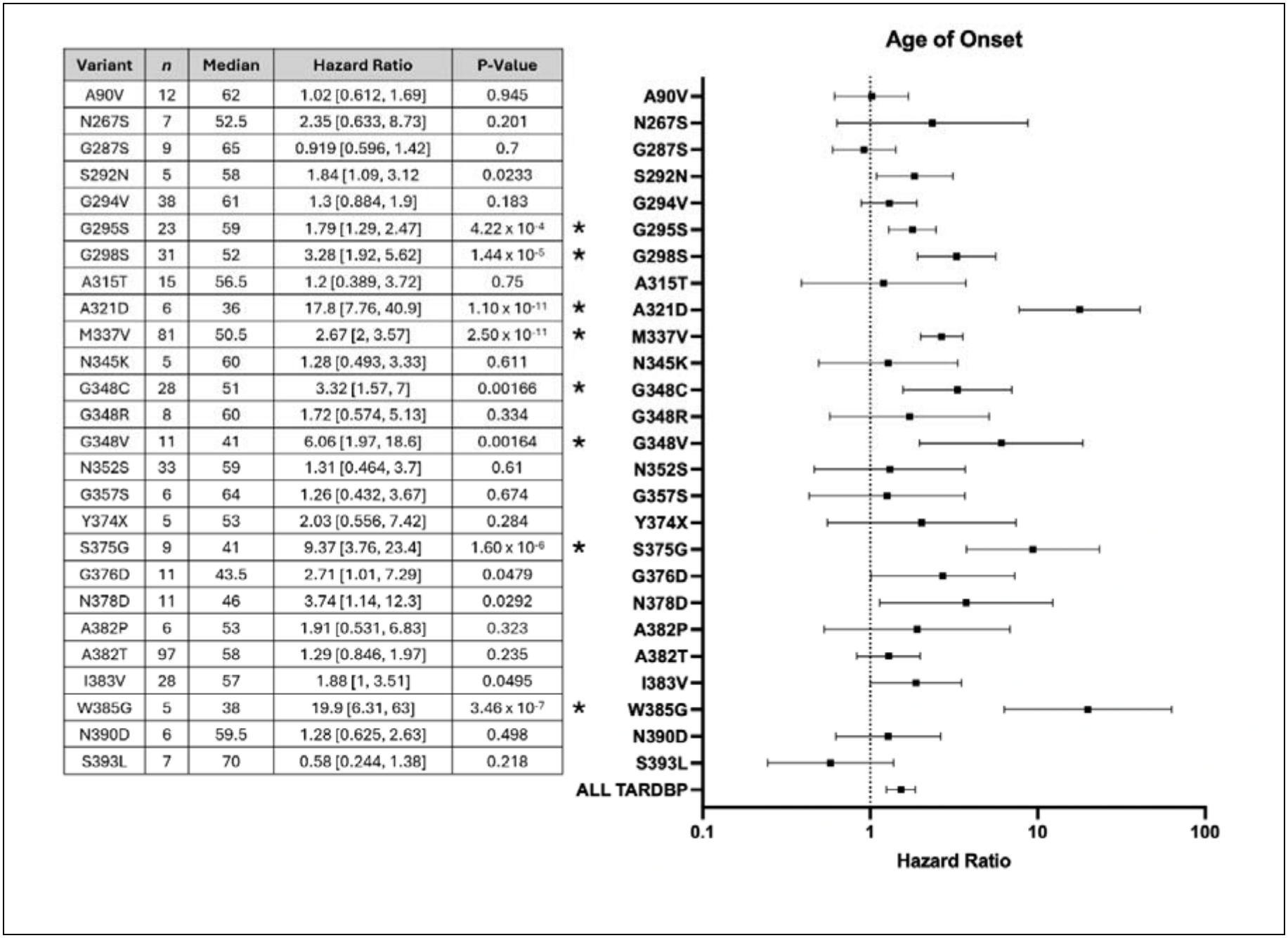
Forest plot of hazard ratios for age at onset across *TARDBP* variants. Cox proportional hazards models were adjusted for sex and site of onset, using sporadic ALS as the reference group. *n* = number of patients included in the adjusted Cox model. Median age of onset for each variant shown. Hazard ratios >1 indicate an earlier age at onset relative to sporadic ALS. Variants reaching Bonferroni-corrected significance (*P* < 0.0019) are indicated by an asterisk. The bottom row shows the overall hazard ratio across all *TARDBP*-ALS cases combined.

Variant-level analysis of disease duration identified two variants with a significant association following Bonferroni correction (**Fig. 4**). M337V was associated with significantly prolonged survival compared to sporadic ALS (HR = 0.206, 95% CI 0.127–0.334, P = 1.29×10□¹□), with a median estimated survival of 164 months (95% CI 136 months – not reached). By contrast, G298S was associated with significantly shorter survival (HR = 5.29, 95% CI 1.81–15.5, *P* = 0.002), with a median estimated survival of only 15 months (95% CI 14–24). This divergence in survival (**Fig. 5**) is particularly notable given that both variants share a similar median age of onset (M337V: 50.5 years; G298S: 52 years) with no significant differences detected between groups (Mann-Whitney U, *P* = 0.81).

**Figure 4.**
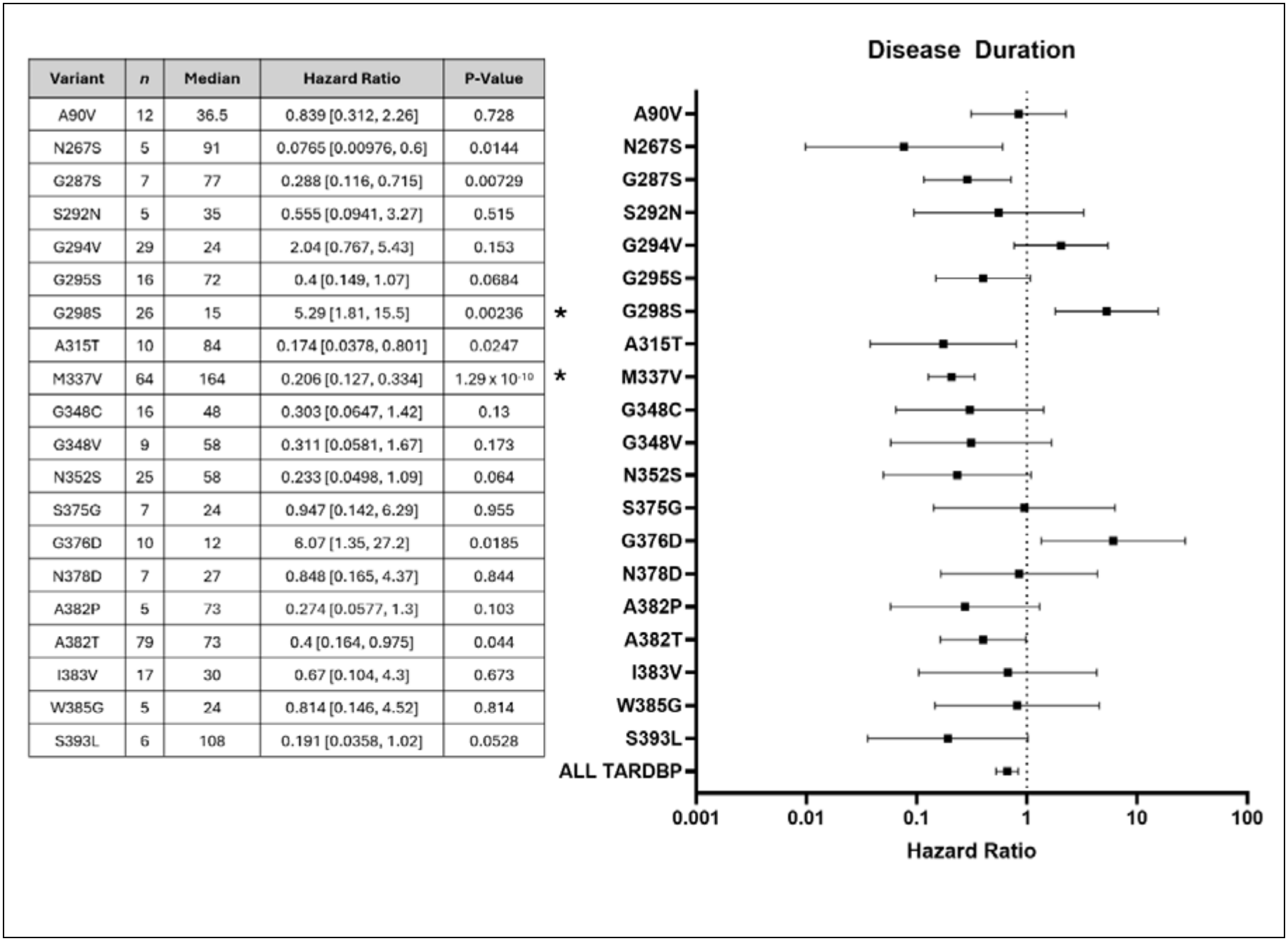
Forest plot of hazard ratios for disease duration across *TARDBP* variants. Cox proportional hazards models were adjusted for sex, site of onset, and age of onset, using sporadic ALS as the reference group. *n* = number of patients included in the adjusted Cox model. Median represents the estimates median disease duration, accounting for the survival status of non-censored individuals at the time of publication. Hazard ratios >1 indicate a shorter disease duration relative to sporadic ALS. Variants reaching Bonferroni-corrected significance (*P* < 0.0025) are indicated by an asterisk. The bottom row shows the overall hazard ratio across all *TARDBP*-ALS cases combined.

**Figure 5.**
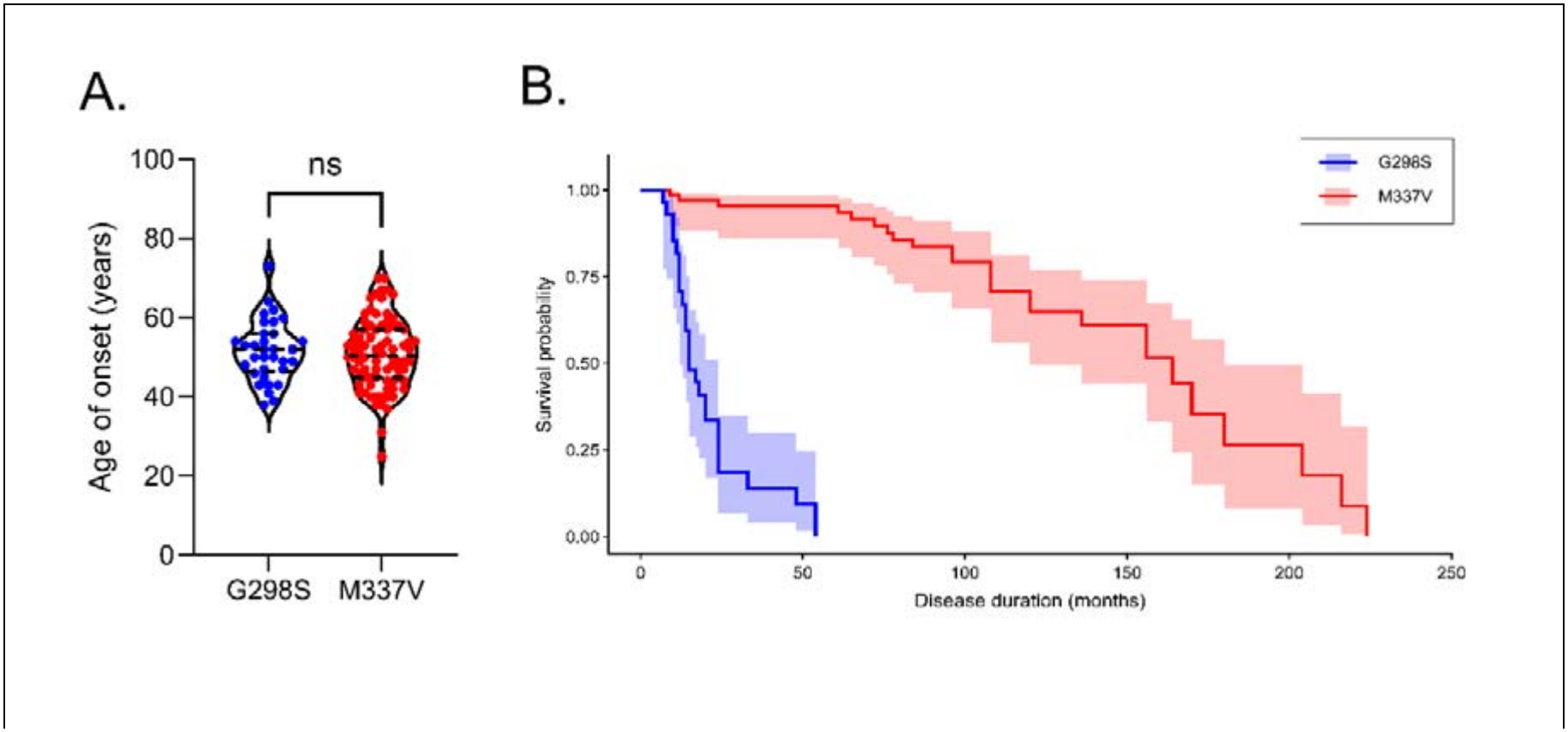
Age of onset and survival for G298S and M337V *TARDBP*-ALS. (**A**) Age of onset for individuals with G298S (*n*=33, median 52 years) and M337V (*n*=82, median 50.5 years). Violin plots showing individual age of onset; error bars indicate the median and interquartile range. Mann-Whitney U, *P* = 0.81; ns, not significant. (**B**) Kaplan-Meier survival curves showing survival probability as a function of disease duration for individuals with G298S (*n* = 28) and M337V (*n* = 65). Shaded regions represent 95% confidence intervals. Median estimated survival was 15 months (95% CI 14–24) for G298S and 164 months (95% CI 136 months – not reached) for M337V. Sample sizes differ between panels due to variation in data availability for age of onset and disease duration. Individuals with no recorded disease duration or survival status were excluded from. Log-rank *P* < 0.0001.

A further five variants showed nominally significant associations, but did not survive Bonferroni correction: G287S, A315T, N267S, G376D, and A382T. With the exception of G376D, all trended toward longer survival compared to sporadic ALS. Full statistical analyses of variant-level age of onset and survival are provided in **Supplementary Table 2.**

### Homozygous TARDBP variants

To date, eight individuals with ALS have been identified with homozygous variants in *TARDBP* in the following variants: G294V,^23^ G357S,^23^ A382T,^24,25^ I383V,^26^ G357S,^23^ A382T,^24,25^ I383V,^26^ and N352S.^27^ The demographic and clinical characteristics of these individuals is shown in **Table 2**. When grouped together, a nominally earlier age of onset was observed when compared to sporadic ALS (CPH: HR = 3.12, 95% CI 1.02–9.5, *P* = 0.046), though this should be interpreted with caution given the very small sample size. No significant differences in disease duration were observed compared to sporadic ALS.

**Table 2.** Demographic and clinical details of individuals with homozygous *TARDBP* variants.

| **Author** | **Mutation** | **Country** | **Sex** | **Family History** | **Age of Onset (years)** | **Disease Duration (months)** | **Status** | **Site of Onset** | **Clinical Diagnosis** |
|---|---|---|---|---|---|---|---|---|---|
| Borghero et al.<sup>25</sup> | A382T | IT | M | Familial | 46-50 | 48 | Alive | Spinal | ALS-FTD, Parkinsonism |
| Mosca et al.<sup>24</sup> | A382T | IT | M | Familial | 61-65 | 166 | Deceased | Spinal | ALS-FTD, Parkinson’s |
| Ticozzi et al.<sup>137</sup> | A382T | IT | F | Sporadic | 41-45 | 17 | Deceased | Bulbar | ALS |
| Corrado et al.<sup>68</sup> | G294V | MA | M | Familial | 41-45 | 24 | Alive | Spinal | ALS |
| Iida et al.<sup>23</sup> | G357S | JP | M | Familial | 41-45 | N/A | N/A | Mixed | ALS |
| Caroppo et al. <sup>26</sup> | I383V | FR | N/A | Familial | 61-65 | 12 | Deceased | N/A | ALS |
| Caroppo et al. <sup>26</sup> | I383V | FR | M | Familial | 61-65 | 36 | Deceased | Spinal | ALS-FTD |
| Van Blitterswijk et al. <sup>27</sup> | N352S | NL | F | Familial | 56-60 | 62 | Alive | Spinal | ALS |

## Discussion

Here, we present a comprehensive genotype-phenotype analysis of 640 ALS patients across 74 non-synonymous coding variants in *TARDBP,* the largest collated *TARDBP*-ALS cohort to date. We demonstrate that *TARDBP*-ALS is characterised by a significantly younger age of onset when compared to a sporadic cohort. Analysis of the most frequent variants revealed that G298S and G376D carriers had the shortest survival, while A321D, S375G and W385G presented at the youngest age. Importantly, variant-level analyses revealed that cohort-level observations are heavily influenced by the M337V variant, which accounts for only 13.8% of *TARDBP-ALS* cases and demonstrates a median estimated survival of 164 months, the longest of any variant. Specifically, removal of M337V alone abolished an apparent survival advantage that was initially observed for *TARDBP*-ALS, and when both M337V and A382T variants were removed together, the remaining *TARDBP*-ALS cases showed significantly worse survival than sporadic ALS.

The phenotypic heterogeneity across *TARDBP* variants is perhaps best illustrated by the contrast between M337V and G298S. Despite sharing a similar median age of onset, these two variants represent near-opposite ends of the *TARDBP*-ALS survival spectrum, as previously observed.^16,17^ In our *TARDBP*-ALS cohort, M337V patients had a median estimated survival of 164 months, compared to just 15 months for G298S patients. Thus, while these two variants are both located in LCD of TDP-43, they may cause neurodegeneration in distinct ways. The different biological effects of these variants may be explained in part by the observation that the LCD contains distinct subdomains; M337V exists in a particularly conserved alpha-helical region comprising residues 316-346, while G298S exists in a less conserved intrinsically disordered region (**Fig. 1**). Another potential explanation for this phenotypic heterogeneity is the nature of the specific amino acid change. M337V is, seemingly, a relatively conservative change, with both methionine and valine being non-polar, while G298S could more substantially alter TDP-43 function as the non-polar glycine is substituted for a polar serine residue.

Confirming hypotheses arising from our analysis requires experimental testing, but few studies have directly compared diverse TDP-43 variants in a physiological context. Molecular pathological studies comparing M337V and G298S knock-in mice in parallel have shown both develop subtle neuroinflammation and motor denervation, but little difference was observed in between the two variants.^28^ Oligodendrocytes generated from patient-derived induced pluripotent stem cell lines harbouring G298S and M337V variants demonstrated cytoplasmic mis-accumulation of TDP-43 compared to wild-type and CRISPR-corrected controls.^29^ Functional Ca^2+^ -permeable α-amino-3-hydroxy-5-methyl-4-isoxazolepropionic acid receptor dysregulation was observed in G298S mutant oligodendrocytes, but not M337V cells, though the varying genetic backgrounds of these lines should be taken into account.

*TARDBP* variants are not uniquely observed in ALS-FTD. Intriguingly, different substitutions at the same *TARDBP* residue can produce entirely distinct clinical phenotypes, as exemplified by the G376D and G376V variants. Substitution of glycine to the negatively charged aspartic acid causes ALS,^30–35^ yet substitution to valine, a hydrophobic amino acid, has been reported to cause distal myopathy in two French families with no history of ALS or FTD.^11^ Similarly, the W385IfsTer10 frameshift variant is associated with rimmed vacuole myopathy,^12^ whereas substitution to either glycine or leucine at the same residue is associated with ALS.^16,32,36,37^ The pathogenic mechanisms that dictate whether a *TARDBP* variant results in a myopathic or neurodegenerative phenotype are unknown.

One of the youngest median ages of onset in our *TARDBP*-ALS cohort was observed in W385G carriers. This aggressive phenotype may be mechanistically explained by the direct disruption of TDP-43 condensation dynamics. Under physiological conditions, TDP-43 undergoes liquid-liquid phase separation (LLPS), a reversible process by which proteins condense into membraneless compartments critical for RNA processing and stress granule assembly. TDP-43 LLPS is primarily facilitated by an α-helical structure in the conserved region of the intrinsically disordered C-terminal LCD. W385 is one of three aromatic tryptophan residues (W334, W385 and W412) in the LCD that play a critical role in condensate formation, and its substitution with glycine has been shown to significantly impair phase separation *in vitro.*^38^

The importance of maintaining normal LLPS dynamics is further illustrated by the ALS-causing Q331K variant, which disrupts helix-helix interactions within the conserved region without breaking the helix itself.^9,39^ Our previous studies in a novel knock-in mouse model revealed that the Q331K variant reduces the ability of TDP-43 splice its own transcript, leading to an increase in stable *TARDBP* transcript and an increase in TDP-43 protein, which could explain the resulting gain in TDP-43 splicing function seen in this model.^40^ Consistent with this, *in vitro* studies have demonstrated that Q331K selectively impairs the condensation-dependent RNA regulatory function of TDP-43, resulting in a 50% reduction in TDP-43 autoregulation relative to wild-type.^10^ Together, these findings support the hypothesis that disrupted TDP-43 phase separation is a key pathogenic mechanism in some *TARDBP* variants.

ALS and FTD associated with TDP-43 pathology represent the clinical extremes of a single disease continuum. The mechanisms that dictate where along this spectrum an individual with a specific *TARDBP* variant falls are poorly understood. Even within a family, an identical variant can produce clinically heterogeneous symptoms. For example, a male aged 61-65 years presented with bvFTD before developing ALS two years later and was found to be homozygous for the I383V variant.^26^ In contrast, their sibling, also homozygous for I383V, presented with spinal-onset ALS at 61-65 years of age and died without evidence of cognitive or behavioural impairment. Individuals with the I383V variant are noteworthy in that they frequently display FTD. Of the 57 I383V patients identified in our cohort, over two-thirds were diagnosed with FTD (*n* = 20 bvFTD, 15 PPA, 3 with ALS-FTD). Sixteen patients were diagnosed with ALS with no reported cognitive impairment, two with an unspecified form of dementia and one with progressive spinal muscular atrophy (SMA).

Incomplete penetrance has been reported in cases of biallelic *TARDBP* variant. A study of Sardinian patients described an individual homozygous for A382T who developed Parkinson’s disease, followed six years later by lower-limb onset ALS. His brother, also homozygous for A382T, was reported to be healthy at the time of publication, aged 66-70.^25^ Other genetic elements that compensate for A382T-linked toxicity are likely to be responsible for incomplete penetrance seen in this relatively closed Sardinian population. Similar findings were reported in a Nordic kindred with compound heterozygous *TARDBP* variants. The A90V and G357R variants were identified in a patient who developed bulbar-onset ALS with dysarthria, aged 66-70 years.^41^ A family member over the age of 70 carrying both variants was also identified but was reported to be healthy. It should be noted that A90V has been reported in neurologically healthy controls,^7^ suggesting that this variant has low penetrance despite its location within the NLS, a region critical for TDP-43 nuclear import.^42^

Although excluded from this study, the importance of UTR variants and their potential to influence TDP-43 function should not be overlooked. Indeed, variants have been reported in people with ALS for both the 5’ UTR^32,43^ and the 3’ UTR^44–46^ of *TARDBP,* the latter being a key region for TDP-43 autoregulation.^47^ Likewise, the extent to which synonymous variants – those that do not result in an amino acid change – may influence TDP-43 function remains unclear. In a study of 215 Chinese sporadic ALS patients, five harboured the A336A synonymous *TARDBP* variant.^48^ Given this uncertainty, gene editing strategies to introduce disease-associated, non-synonymous variants into model systems should take care to avoid deliberately introducing synonymous changes merely to facilitate CRISPR/Cas9 gene editing.

In conclusion, this study highlights that specific *TARDBP* variants can be associated with distinct phenotypes, likely due to different effects of each allele on TDP-43 function. Understanding the mechanisms underlying this diversity should help to identify allele specific therapeutic approaches. Genotype-phenotype knowledge will also help inform decisions regarding the likely therapeutic efficacy of allele-specific knockdown. More broadly, this knowledge will also enlighten our understanding of how TDP-43 should function under normal circumstances and thereby help in the development of treatments that target TDP-43 in patients with sporadic TDP-43 proteinopathies.

Finally, while much of the current research focus is on TDP-43 RNA splicing function, it is important to note that TDP-43 is capable of many other functions including DNA repair, transcriptional regulation, micro RNA processing and axonal RNA transport. To what extent the variants we highlight here affect each of these processes remains to be determined, but it will be interesting to determine whether the variants can be ‘binned’ into specific categories of malfunction. A systematic analysis of the variants in parallel would be a valuable approach to dissecting this question.

## Study Limitations

The sporadic ALS comparator cohort utilised in our analysis was derived from ALS datasets in five European populations (UK, Netherlands, Italy, Ireland and Belgium) and the United States and is therefore likely to be predominantly of white European ancestry. Approximately one-third of collated *TARDBP*-ALS cases with a recorded country of origin came from outside of Europe and the United States – predominantly from East Asian countries including China, Taiwan and Japan (**Supplementary Table 1**). This represents a significant limitation, as the use of a predominantly white European comparator cohort may not be appropriate for all variants in our dataset. This is particularly relevant for G298S, which has been identified as a founder mutation in Southern China.^49^ All but one of the G298S cases presented in our *TARDBP*-ALS dataset were identified in East Asian populations. Comparing *TARDBP*-ALS cases to more ancestrally diverse comparator cohorts would help to validate and strengthen the findings presented here.

## Data availability

Data used in the preparation of this article were obtained from the ANSWER ALS Data Portal (AALS-01184). For up-to-date information on the study, visit https://dataportal.answerals.org Project MinE data are available here: https://www.projectmine.com/research/data-sharing/ To gain access to the data, an account request must be made to. Data access will require the completion of a data access request. Further information about data access can be found at https://www.projectmine.com/research/data-sharing/. SOD1-ALS browser used for analysis against SOD1 and sporadic comparator cohorts can be found at https://sod1-als-browser.rosalind.kcl.ac.uk/. Clinical details of collated *TARDBP* variant cases are in the accompanying **Supplementary Table 1**^7,8,11,12,16,17,23–27,30–37,41,43–46,49–155^ file. Full statistical analyses of variant-level age of onset and survival are provided in **Supplementary Table 2.** Supplementary materials are available from the authors upon request and will be published with the peer reviewed version of the manuscript.

## Data Availability

All data produced in the present study are available upon reasonable request to the authors

## Acknowledgments

Clinical data used in the preparation of this article were obtained the NYGC ALS Consortium, Project MinE ALS Sequencing Consortium and AnswerALS Foundation Program. All NYGC ALS Consortium activities are supported by the ALS Association (ALSA, 19-SI-459), The Target ALS Human Postmortem Tissue Core, New York Genome Center for Genomics of Neurodegenerative Disease, Amyotrophic Lateral Sclerosis Association and TOW Foundation. For up-to-date information on the AnswerALS program, visit https://www.answerals.org. The authors acknowledge use of the King’s Computational Research, Engineering and Technology Environment (CREATE) (https://create.kcl.ac.uk), which is delivered in partnership with the National Institute for Health and Care Research (NIHR) Biomedical Research Centres at South London and Maudsley and Guy’s and St. Thomas’ NHS Foundation Trusts and part-funded by capital equipment grants from the Maudsley Charity (award 980) and Guy’s and St. Thomas’ Charity (TR130505).

## Author contributions

LC conducted the literature search with help from DK. ST acquired and filtered clinical data from ProjectMinE, AnswerALS and NYGC ALS Consortia. LC performed all data analysis, utilising the SOD1-ALS browser. LC, JS and AI supervised the study and contributed to experimental design. LC and JS wrote the manuscript.

## Abbreviations

ALS: amyotrophic lateral sclerosis
FTD: frontotemporal dementia
TDP-43: TAR DNA-binding protein of 43 kDa
CPH: Cox proportional hazards
NLS: nuclear localisation sequence
RRM: RNA-recognition motif
LCD: low-complexity domain
CR: conserved region
fs: frameshift
delins: deletion/insertion
UTR: untranslated region

---

**Supplementary Figure 1.**
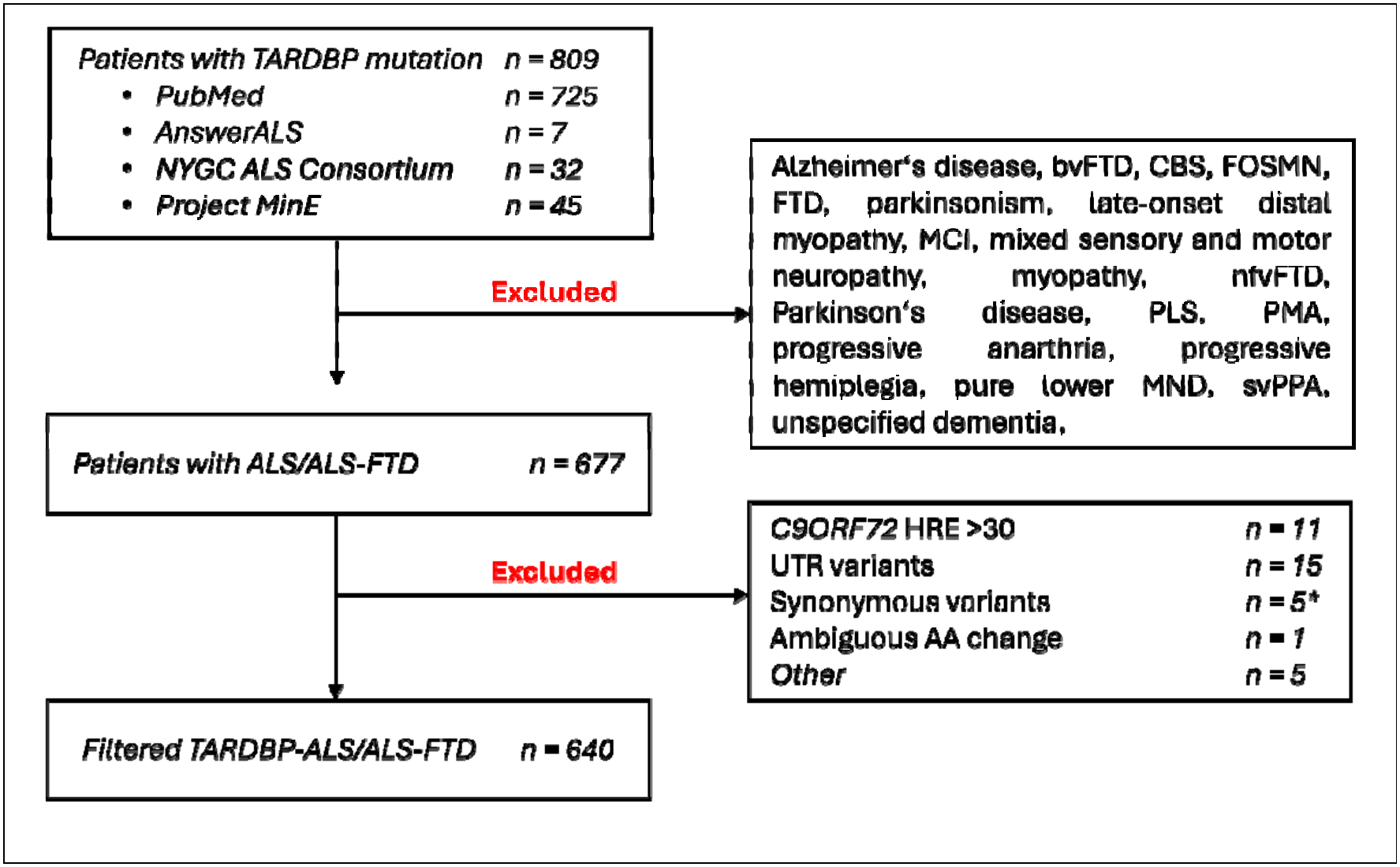
Modified CONSORT diagram of *TARDBP* variant carriers included in analysis. Number of clinical records obtained from each source are shown. Records were excluded due to apparent duplicates, missing/spurious data, or due to clinical diagnosis. Synonymous variants identified in TARDBP-ALS: A66A, A321A, L330L and P19P. One individual* with the synonymous L330L variant also had a mutation in SOD1. AA, amino acid; bvFTD, behavioural variant FTD; CBS, corticobasal syndrome; FOSMN, facial onset sensory and motor neuropathy; FTD, frontotemporal dementia; HRE, hexanucleotide repeat expansion; MCI, mild cognitive impairment; MND, motor neuron disease; nfvFTD, non-fluent variant FTD; PLS, primary lateral sclerosis; PMA, progressive muscular atrophy; svPPA, semantic variant primary progressive aphasia; UTR, untranslated region.

**Supplementary Figure 2.**
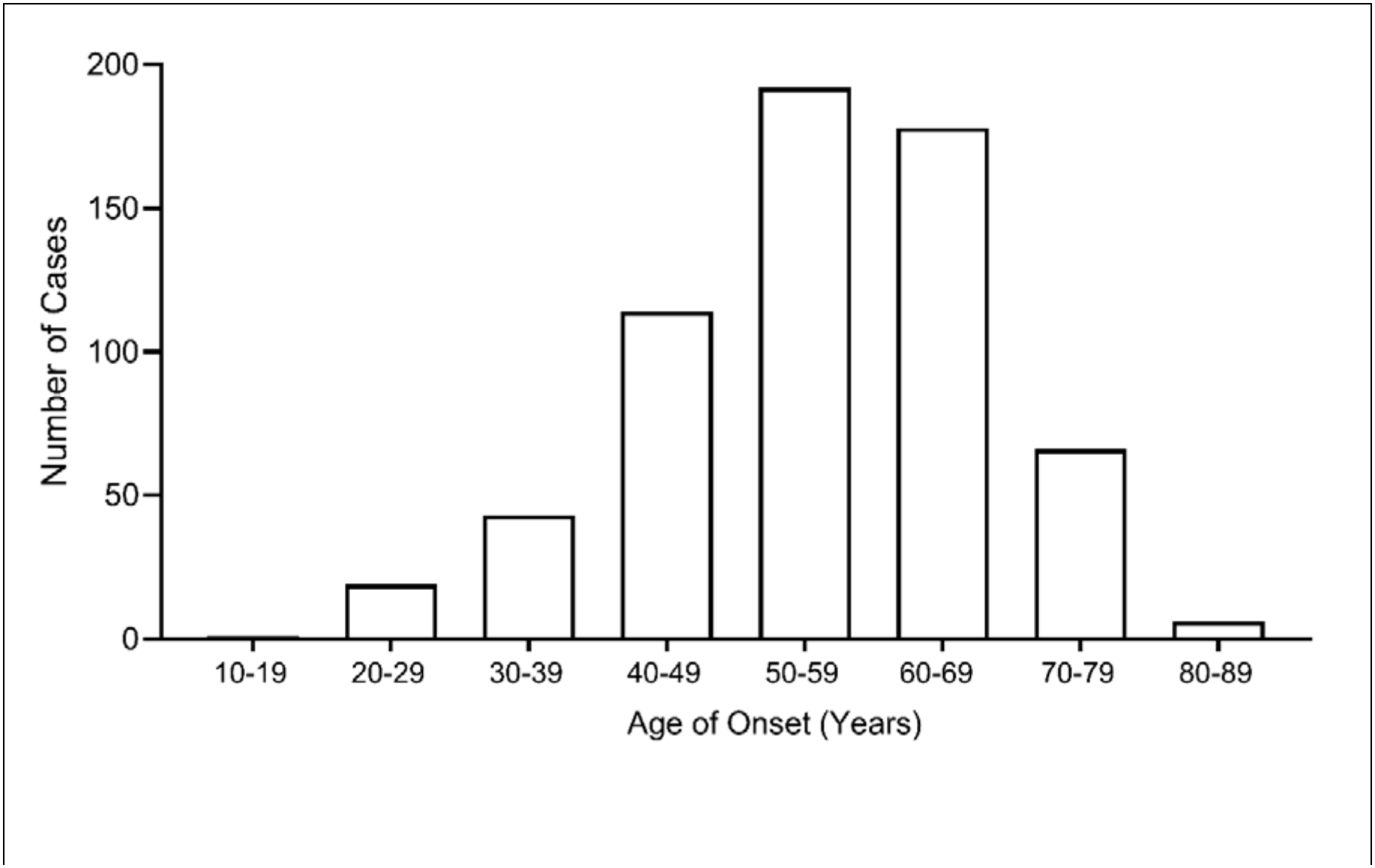
Age of onset distribution in *TARDBP*-ALS. Histogram showing the number of cases by age of onset in decade intervals (*n* = 619 with recorded age of onset). The highest frequency of cases presented in the 50–59 year age group (*n* = 190).

**Supplementary Figure 3.**
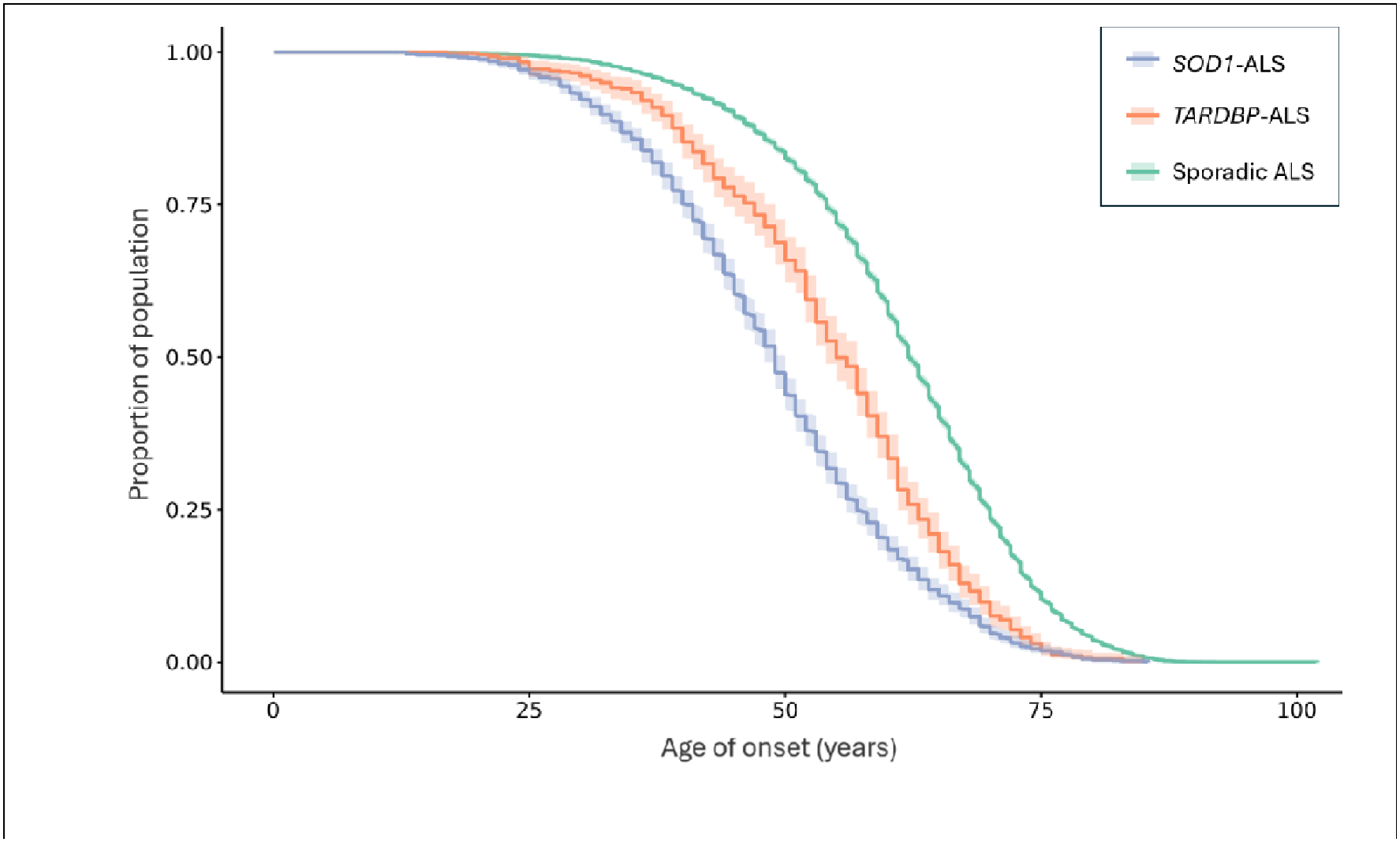
Age of onset is earlier in *TARDBP*-ALS than sporadic ALS. Kaplan-Meier age of onset curves showing the probability of not yet having developed ALS as a function of age in years for *TARDBP*-ALS (median estimated age of onset 55 years), sporadic ALS (62 years) and SOD1-ALS (49 years); SOD1-ALS is shown for comparison. Shaded regions represent 95% confidence intervals. *TARDBP*-ALS was associated with a significantly younger age of onset compared to sporadic ALS (adjusted CPH: HR = 1.53, 95% CI 1.29–1.81, *P* = 1.22×10□□).

**Supplementary Figure 4.**
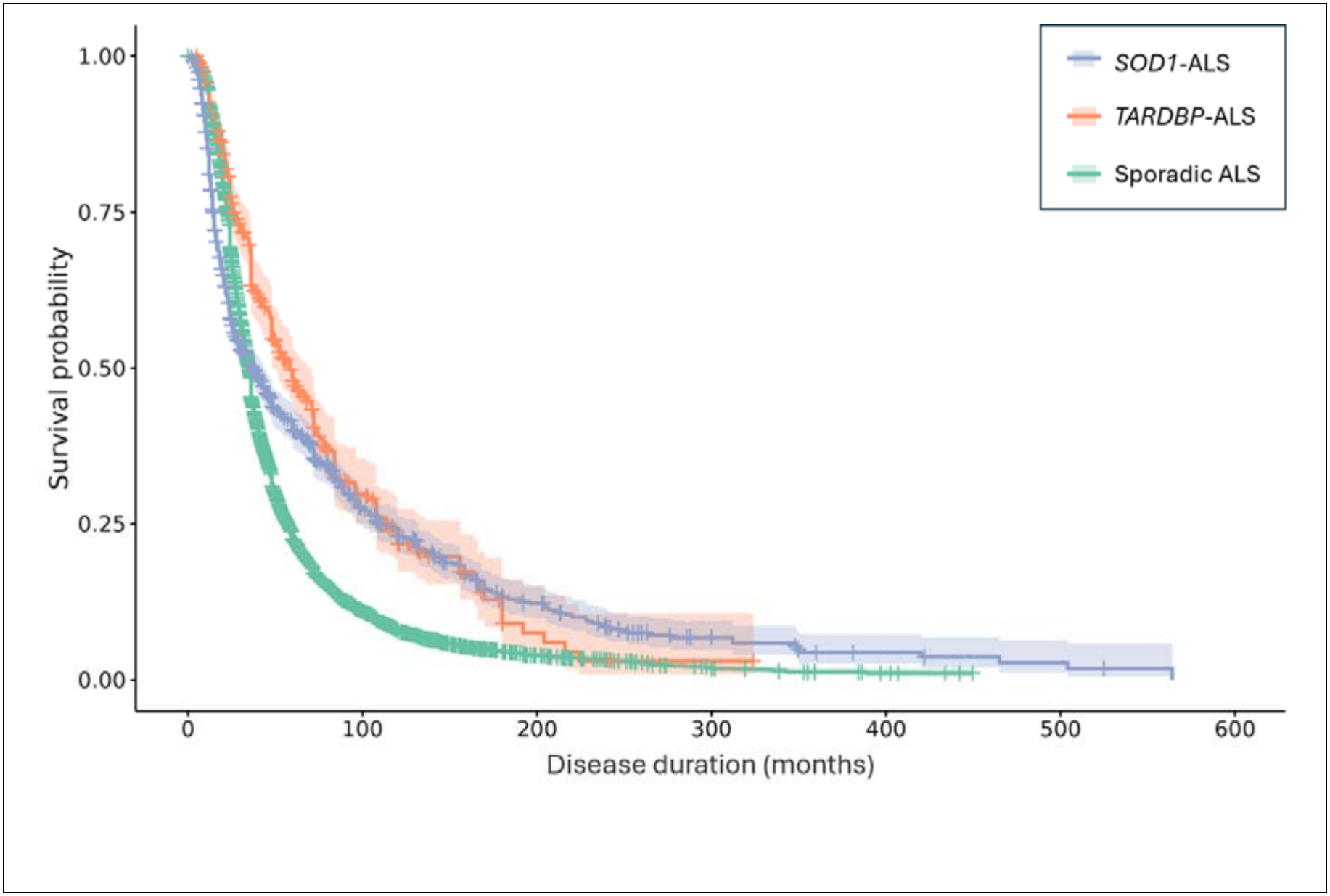
Survival is longer in *TARDBP*-ALS than sporadic ALS. Kaplan-Meier survival curves showing survival probability as a function of disease duration in months for *TARDBP*-ALS (median estimated survival 58 months, 95% CI 50–70), sporadic ALS (35 months, 95% CI 34–36), and SOD1-ALS (38 months); SOD1-ALS is shown for contextual comparison. Shaded regions represent 95% confidence intervals. In unadjusted analysis, *TARDBP*-ALS was associated with significantly longer survival than sporadic ALS (unadjusted CPH: HR = 0.583, 95% CI 0.522–0.652; log-rank *P* = 1.135×10□¹□). After adjustment for sex, site of onset, and age of onset, this survival advantage remained significant (adjusted CPH: HR = 0.661, 95% CI 0.525–0.833, *P* = 4.38×10□□).

**Supplementary Figure 5.**
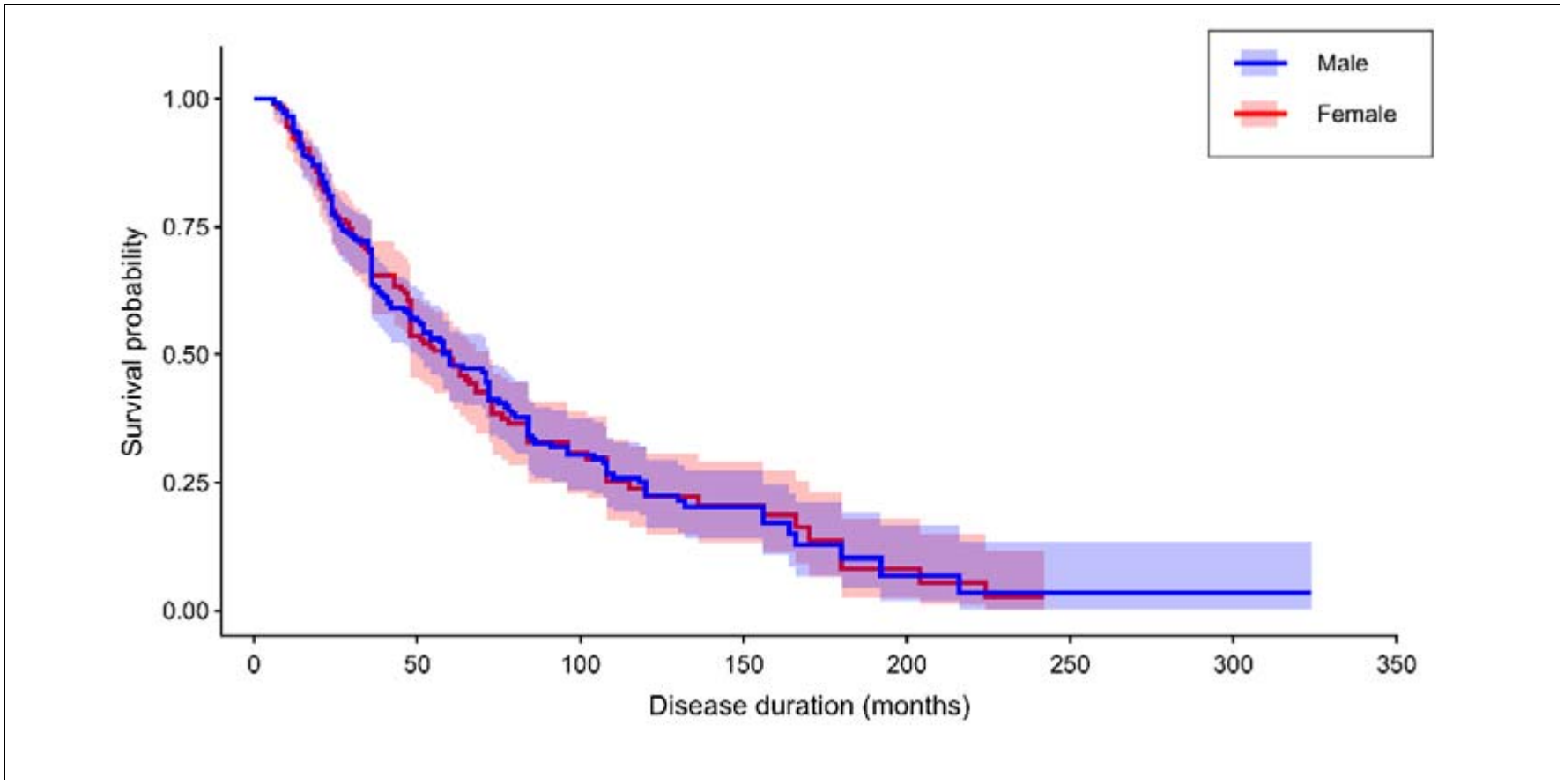
Survival does not differ between males and females with *TARDBP*-ALS. Kaplan-Meier survival curves showing survival probability as a function of disease duration in males (n=253) and females (n=184) with *TARDBP*-ALS. Shaded regions represent 95% confidence intervals. Median estimated survival was 60 months in both sexes. Individuals with no recorded disease duration or survival status were excluded. Log-rank *P* = 0.984.

