## Supplementary figures and images for "Genotype-phenotype analysis of *TARDBP* variants"

### Supplementary Figure 1

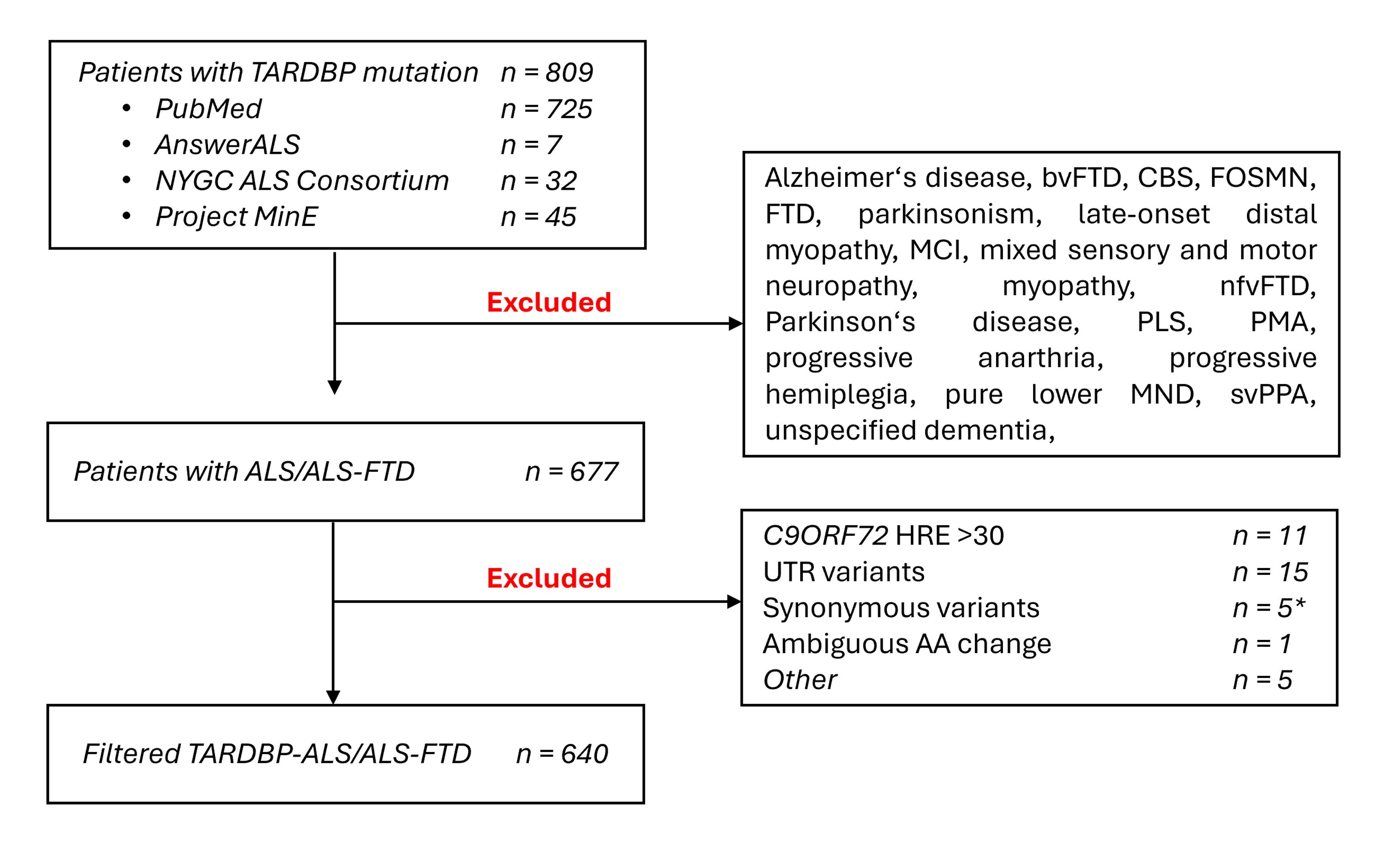

### Supplementary Figure 2

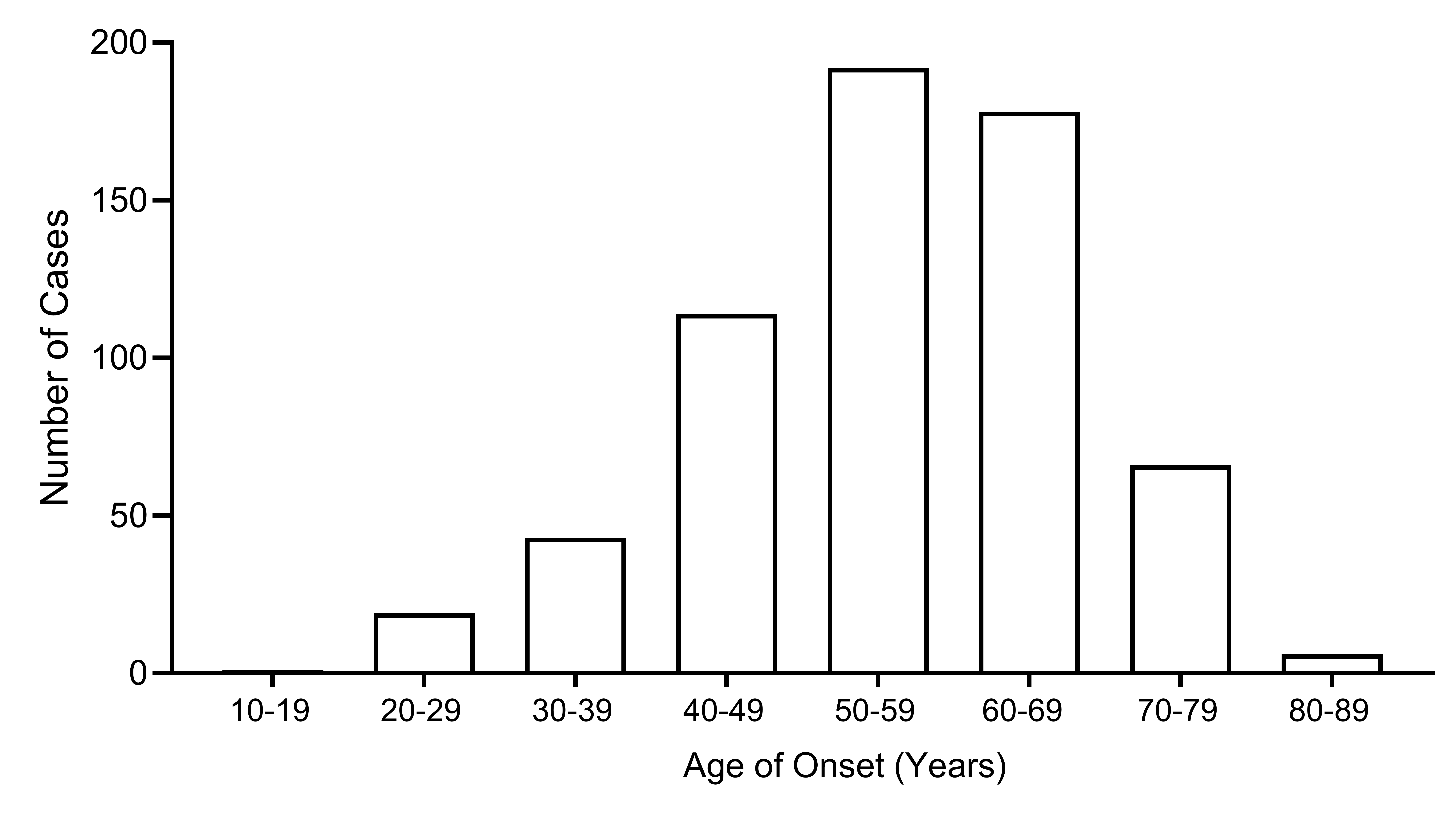

### Supplementary Figure 3

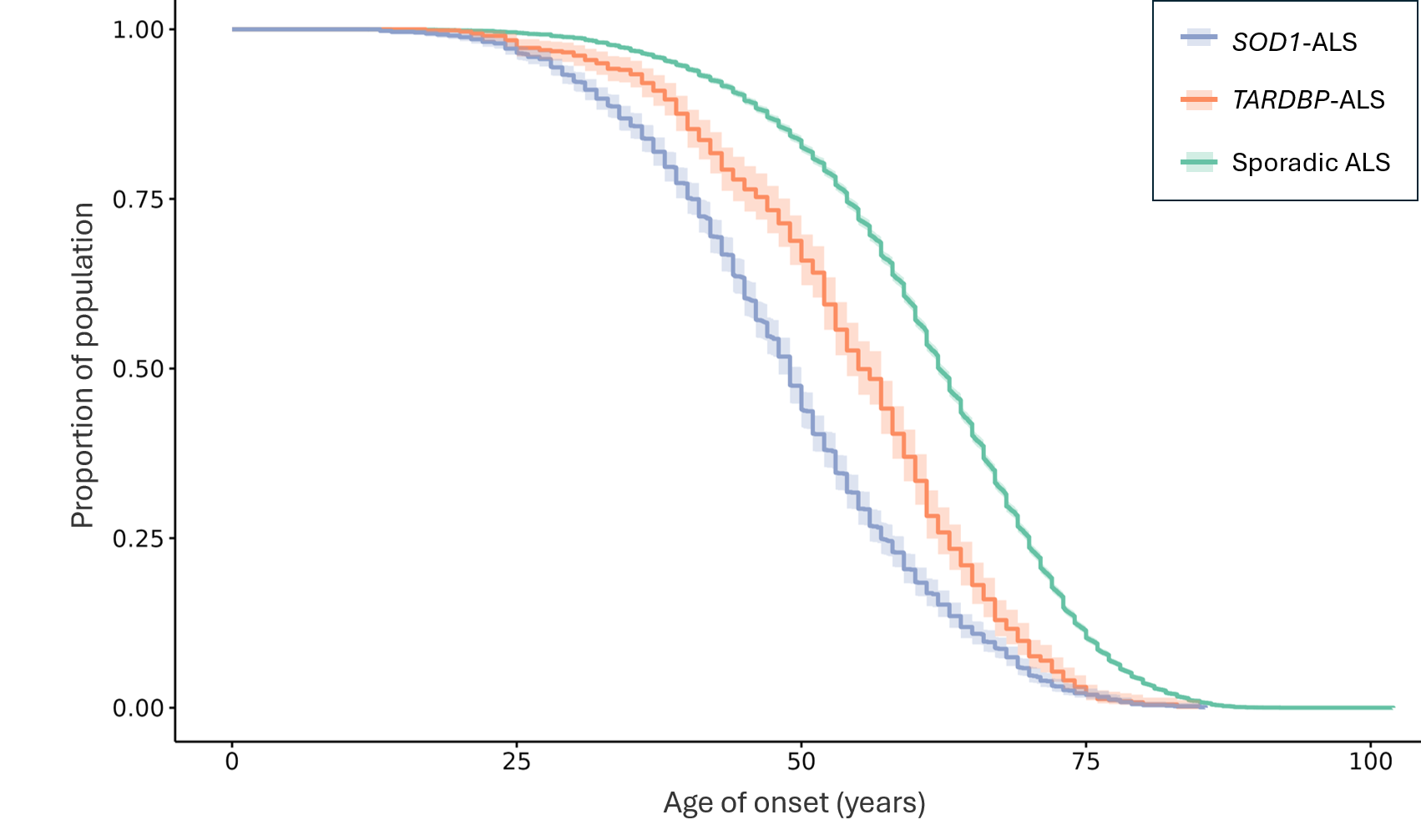

### Supplementary Figure 4

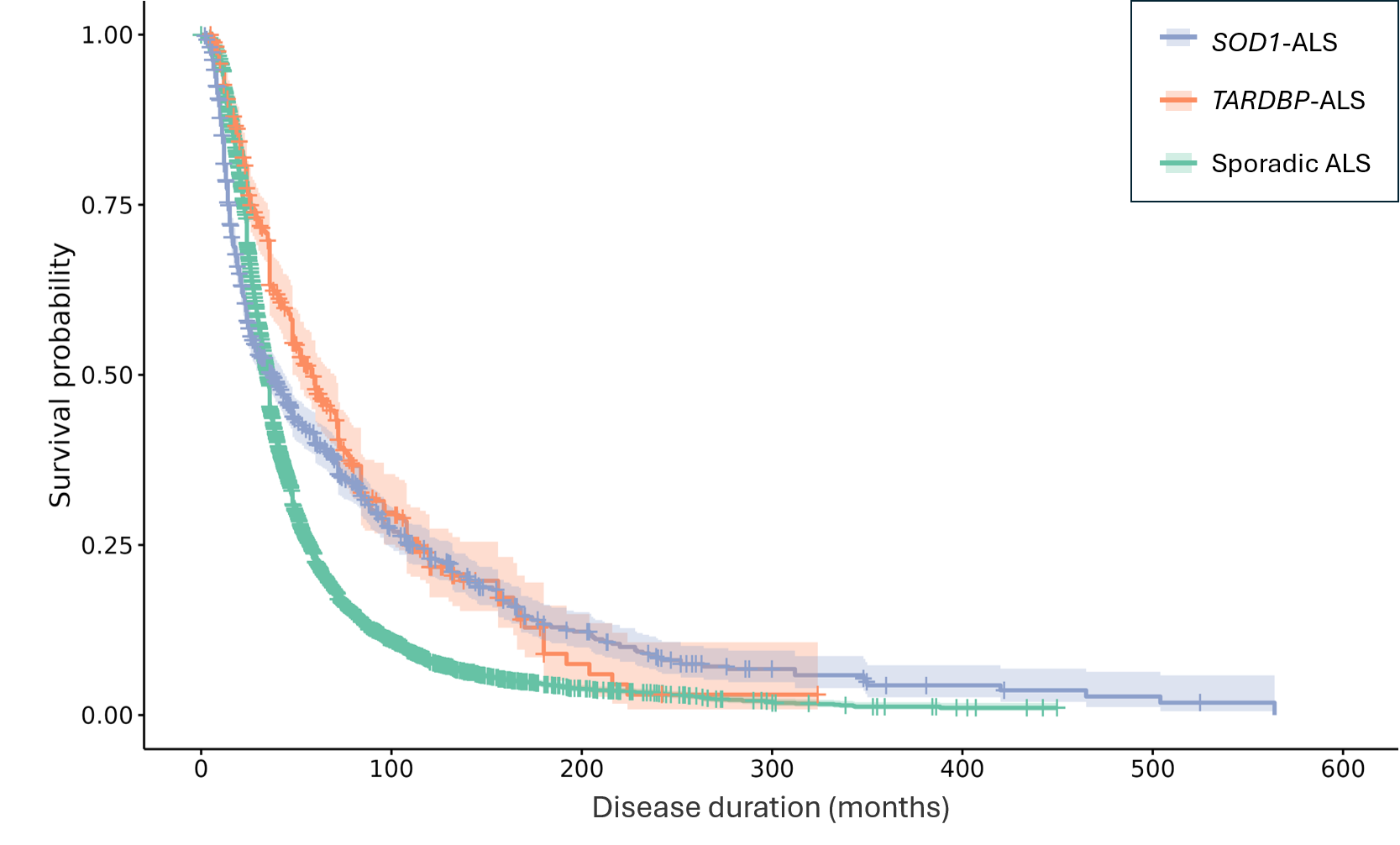

### Supplementary Figure 5

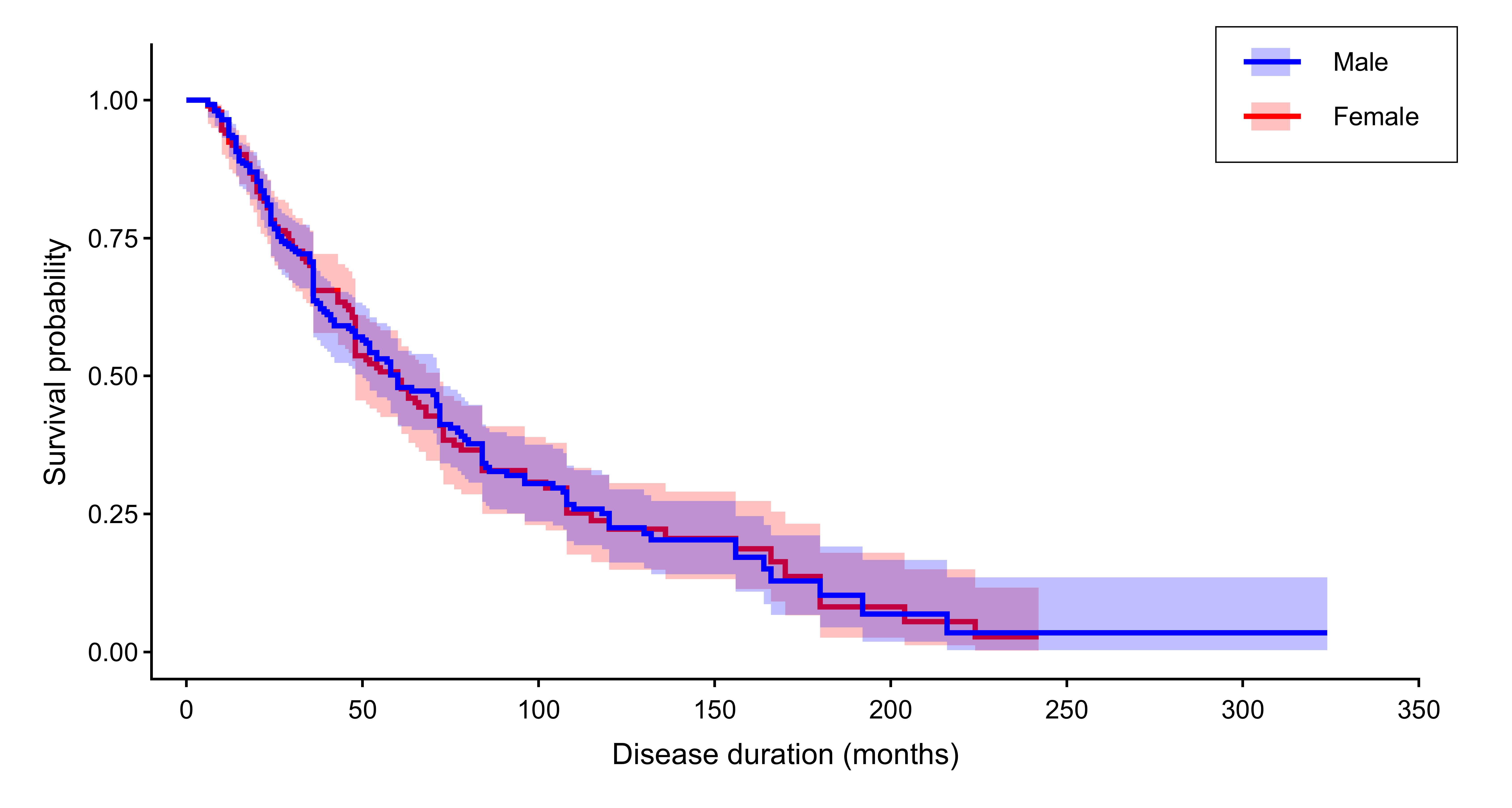
